# Impact of Bronchial Artery Blood Supply on Pulmonary Artery Angioplasty for Chronic Thromboembolic Pulmonary Hypertension

**DOI:** 10.64898/2026.12.21.26370816

**Authors:** Hirofumi Koike, Eijun Sueyoshi, Chika Somagawa, Minoru Morikawa, Ryo Toya, Yuki Ueno, Satoshi Ikeda, Kouji Maemura

**Affiliations:** Department of Radiology, Nagasaki University Graduate School of Biomedical Sciences, Nagasaki University School of Medicine, 1-7-1 Sakamoto, Nagasaki 852-8501, Japan; Department of Cardiovascular Medicine, Nagasaki University Graduate School of Biomedical Sciences, Nagasaki, Japan Department of Cardiovascular Medicine, Nagasaki University School of Medicine, 1-7-1 Sakamoto Nagasaki 852-8501, Japan

**Keywords:** Balloon pulmonary angioplasty, chronic thromboembolic pulmonary hypertension, dual-energy computed tomography, lung perfusion blood volume, systemic circulation

## Abstract

**Background:** Balloon pulmonary angioplasty (BPA) is used to treat patients with inoperable chronic thromboembolic pulmonary hypertension. In patients with chronic thromboembolic pulmonary hypertension, reduced pulmonary arterial flow frequently causes bronchial artery dilation and increased systemic arterial blood flow to the lungs. However, whether BPA should be performed in regions supplied by this systemic collateral circulation remains unclear. This study aimed to evaluate the effect of the systemic bronchial circulation on the therapeutic efficacy of BPA.

**Methods:** We retrospectively studied 58 patients with chronic thromboembolic pulmonary hypertension over 11 years in a single institution. Regions that showed a defect on single-photon emission computed tomography but retained iodine on lung perfusion blood volume images were defined as having systemic circulation before performing BPA. The patients were classified into those who underwent BPA in areas of systemic circulation (systemic circulation group; n=31) and those who did not have BPA performed in these areas (non-systemic circulation group; n=27). We examined whether there was a difference in treatment efficacy between these two groups.

**Results:** There was no significant difference in pulmonary arterial pressure, cardiac output, pulmonary vascular resistance, 6-min walking distance, tricuspid regurgitation pressure gradient, brain natriuretic peptide concentrations, percent diffusing capacity of the lungs for carbon monoxide, or partial pressure of arterial oxygen before and after BPA between the two groups.

**Conclusions:** There is no difference in treatment efficacy in patients with chronic thromboembolic pulmonary hypertension in whom BPA is performed in regions with or without systemic collateral circulation.

**WHAT IS KNOWN:**

- Balloon pulmonary angioplasty (BPA) is useful treatment for patients with inoperable chronic thromboembolic pulmonary hypertension (CTEPH).
- In patients with CTEPH, reduced pulmonary arterial flow causes bronchial artery dilation and increased systemic arterial blood flow to the lungs, but whether BPA should be performed in regions supplied by this systemic collateral circulation remains unclear.

**WHAT THE STUDY ADDS:**

- In lungs showing bronchial artery dilation, there were fewer defects on lung perfusion blood volume images than on single-photon emission computed tomography images than in lungs without such dilation.
- This finding suggests an increase in blood flow in the systemic circulation associated with bronchial artery dilation.
- BPA for areas with increased blood flow in the systemic circulation did not affect the therapeutic effect.

## Introduction

Chronic thromboembolic pulmonary hypertension (CTEPH) is characterized by obstruction of the pulmonary vascular bed by chronic pulmonary thromboembolism (PTE) and vascular remodeling, which can lead to right-sided heart failure and a poor prognosis.^1^ Surgical pulmonary endarterectomy is an established treatment in patients with operable CTEPH.^2^ However, limited postoperative reduction in pulmonary vascular resistance (PVR) occurs in some patients because of distal, surgically inaccessible PTE, or considerable small vessel arteriopathy.^3^ Balloon pulmonary angioplasty (BPA) is available for treating patients with inoperable CTEPH.^4^ Subtotal and total occlusions by PTE in the pulmonary artery (PA) represent the most challenging targets during BPA. ^5^ Successful recanalization of these lesions has been shown to be critical for hemodynamic improvement.^6^ However, the development of dilated bronchial arteries often occurs in patients with CTEPH, and this might reflect increased systemic collaterals because of decreased pulmonary arterial circulation.^7, 8^ However, whether BPA should be performed in regions with increased systemic collateral blood flow remains unclear. To the best of our knowledge, no previous studies have evaluated the difference in the therapeutic effect of BPA between areas with and those without increased systemic blood flow.

Dual-energy CT (DECT) pulmonary angiography can visualize the local distribution of iodinated contrast agents. Post-processing software is used to subtract 80 kV from 140 kV images to produce an iodine distribution map (lung perfusion blood volume [PBV]). Lung PBV images reflect the iodine distribution from not only the PA but also systemic collateral supply in the pulmonary parenchyma.^9, 10^ As a result, perfusion defects in patients with CTEPH sometimes do not match between lung PBV and lung perfusion single-photon emission computed tomography (SPECT).^11–13^

We hypothesized that areas with decreased pulmonary arterial blood flow and increased blood flow in the systemic circulation in patients with CTEPH can be detected using lung PBV images and lung perfusion SPECT. We also hypothesized that the BPA-treated area can be divided into areas with increased systemic blood flow and areas without such an increase, allowing for the evaluation of a difference in treatment efficacy. To verify this hypothesis, this study aimed to investigate the presence or absence of a dilated bronchial artery and the differences in defect areas between lung PBV images and SPECT images. We believed that by using this method, we could investigate the effect of blood flow in the systemic circulation on the therapeutic effect of BPA, which was the primary objective of this study. The secondary objective was to examine the effect of the systemic circulation on the safety of BPA.

## Methods

### Patient population

Our institutional review board approved this study and written informed consent was waived by the institutional review board because the study was retrospective. Patients were identified through a retrospective review of the medical records at a single medical institution. Between April 2014 and November 2025, 95 consecutive patients (19 [20%] men and 76 [80%] women; mean ± standard deviation age: 65.8±13.1 years) were diagnosed with CTEPH for the first time. This study focused exclusively on the initial BPA; subsequent BPAs were not included because differences in the effectiveness of the first BPA and changes in hemodynamics by BPA may make it difficult to evaluate the results. The diagnosis of CTEPH was established in accordance with the 2022 European Society of Cardiology/European Respiratory Society guidelines for PH (pulmonary hypertension).^14^ Among these patients, 65 underwent BPA in our hospital. They were considered to have inoperable disease because they had distal, surgically inaccessible thromboembolism. The assessment of the patient’s status was based on a detailed medical history, thorough physical examination, and multiple imaging modalities (echocardiography, lung ventilation/perfusion scintigraphy, right heart catheterization, and DECT).

In this study, patients who had undergone DECT and lung perfusion SPECT within 1 month before BPA were included. Patients who had not undergone DECT or SPECT, or who had undergone such images more than 1 month before BPA, were excluded from the study. Patients who had undergone BPA at another institution and received subsequent treatments at our hospital were also excluded (Figure.1).

### DECT acquisition protocol

DECT was performed within 1 month before BPA. In this study, all patients were examined with a SOMATOM Definition Flash dual-source computed tomography (CT) scanner (Siemens Healthcare, Forchheim, Germany) in the dual-energy mode. First, non-contrast chest CT images were obtained. The examination was then repeated with a dynamic contrast-injection protocol. Injections were administered by a 20-gauge cannula in an antecubital vein. High-concentration, iodine-based Omnipaque 300 contrast material (Daiichi-Sankyo, Tokyo, Japan) was administered at a flow rate of 4.0 mL/s (total volume, 1.35 mL/kg) with a 20 mL saline chaser at 4.0 mL/s.

CT scanning began 17 s from the start of injection. To avoid streak artifacts caused by highly concentrated contrast material in the subclavian vein or superior vena cava, the scans were performed in the caudocranial direction to enable the chaser bolus being injected by the time the scan reached the upper chest.

Other scan parameters were as follows: tube voltage, 140 kVp and 100 kVp at 260 effective mAs; attenuation-based tube current modulation; rotation time, 0.28 s; pitch, 0.7; and collimation, 128×0.6 mm. Coverage was from the lung apex to the lung base. CT angiography images were reconstructed with a specific medium-soft convolution kernel (D30), without edge modification, at a 2.0 mm slice thickness and 2.0 mm increments.

Iodine distribution maps of the lungs (lung PBV) were generated according to three-material (soft tissue, air, and iodine) decomposition using a Syngo Multimodality Workstation (Siemens Healthcare) with specific dual-energy post-processing software.

### Lung perfusion SPECT/CT acquisition protocol

Perfusion SPECT/CT was also performed within 1 month before BPA. All patients were examined with using a double-headed gamma camera (Siemens Symbia T; Siemens Medical Systems) equipped with low-energy, high-resolution collimators. SPECT acquisition started after a slow intravenous injection over two or three breathing cycles of 185 MBq Tc99m-labeled macroaggregated albumin in the upright position and taking deep breaths. A 360° acquisition in the supine position with 32 projections, 8 s per projection, and a matrix of 128×128 was used. Anteroposterior planar images were also acquired. Finally, a low-dose CT image was acquired (3 mm slice thickness; 130 kV). Images were reconstructed using three-dimensional iterative reconstruction (Flash 3D, 4 iterations and 8 subsets) and were then transferred to a Siemens Syngo workstation with MI application software (Siemens Healthineers).

### Image analysis for bronchial artery dilation

CT angiography images were retrospectively assessed by two cardiovascular radiologists (C.S. and H.K., with 12 and 14 years of experience of reading cardiovascular CT scans, respectively). The radiologists were blinded to the patients’ clinical conditions and worked independently. They viewed axial CT angiography images (soft tissue window setting), which had a slice thickness of 1.0 mm and a 1.0 mm slice interval. The radiologists evaluated the dilation of the right and left bronchial arteries. In each patient, the CT angiography images were assessed for visible bronchial arteries by finding enhancing, small, round, or curvilinear structures in the mediastinum and tracing them along the bilateral main bronchi.^15, 16^ The most proximal site from the origin of both bronchial arteries was measured. If the patients had a common bronchial artery trunk, which supplies the lungs bilaterally, both bronchial arteries were measured at the site after branching. Bronchial arteries with a diameter greater than 1.5 mm were considered to be dilated.^16–18^ When different findings were obtained, the radiologists reviewed the dataset to reach a consensus.

### Image analysis of areas with increased blood flow in the systemic circulation

Lung perfusion SPECT images were assessed by the same two radiologists who were blinded and worked independently. They evaluated lung perfusion in 18 lung segments (right S1–10, left S1+2–10). The segments were scored as “defect” or “no defect” for all patients using axial and coronal lung perfusion SPECT images. Segments with a defect on lung perfusion SPECT images were then compared with the axial and coronal lung PBV images. We defined segments where the defect volume on lung PBV was less than half of the segmental defect volume on lung perfusion SPECT as “non-perfusion defect segments” or so-called “discrepancy segments.” We also defined segments where the defect volume on lung PBV was greater than half of the segmental defect volume on lung perfusion SPECT as “perfusion defect segments” or so-called “no discrepancy segments.” These definitions were obtained using the scoring reference for lung PBV images suggested by Takagi et al.^19^ We speculated that the systemic circulation would be increased in discrepancy segments.

In the case of different findings, the data set was reviewed to reach a consensus. Two radiologists reached a consensus for all images.

### BPA procedure

Based on the pre-BPA results of DECT, lung perfusion SPECT, and pulmonary angiography, the cardiologists in our hospital decided which branches of the PAs to dilate. PA segments with signs of intravascular webs, filling defects, or complete occlusion were selected for dilation. All procedures were performed in our hybrid endovascular operating room with fixed angiographic equipment (Siemens Medical Solutions, Forchheim, Germany). At the start of the BPA procedure, all patients received an intravenous bolus of 2,000 units of unfractionated heparin. BPA was performed using a soft-tipped, 0.035-inch Radifocus Guidewire M (Terumo Corp., Tokyo, Japan) to enter a distally stenotic or occluded PA. A 0.014-inch Cruise guidewire (Asahi Intecc Co., Ltd., Tokyo, Japan) was used to traverse the lesion, and after across the obstruction a 0.014-inch Command guidewire (Abott Japan LLC., Tokyo, Japan) and a 1.8Fr Prominent microcatheter (Tokai Medical Products, Inc., Aichi, Japan) was replaced, and the vessel was then dilated by inflating the balloon (range of sizes, 2.0–7.0 mm; Ikazuchi Pad; Kaneka, Osaka, Japan) until the indentation disappeared. Every BPA was repeated at an interval of 4 to 15 weeks with the goal of achieving a mean pulmonary artery pressure (PAP) of 25 mmHg.

However, this study focused only first BPA. The patients underwent first BPA procedures from April 2014 to November 2025, with performance of DECT and lung perfusion SPECT before BPA. The average BPA-treated areas were 6.2 segments, the maximum was 12 segments, and the minimum was 3 segments per session. In this study, the success of the BPA treatment in the targeted segments was confirmed via pulmonary angiography. Although there were a few segments where an attempt to perform BPA was unsuccessful, these segments were not included in the treatment segments in this study.

### Hemodynamic studies

The mean pulmonary capillary wedge pressure, PAP, cardiac output (CO), cardiac index (CI), and PVR were measured before and after BPA by standard right heart catheterization.^20^ CO was determined using the Fick method^21^ and corrected body surface area.

Echocardiographic examinations were performed by experienced cardiologists with more than 5 years of experience in cardiac echo in our hospital using a Toshiba Artida ultrasound machine (Toshiba Medical Systems Corp., Tochigi, Japan) with 2.5 MHz transducers, within 1 day of BPA, and the results were digitally recorded. The dimensions of the right and left ventricles were measured in the parasternal long axis view and in the right ventricular focused view at the level of the mitral and tricuspid valve tips in late diastole, as defined by the R wave of continuous electrocardiographic tracing. After recording the tricuspid valve peak systolic velocity with continuous-wave Doppler echocardiography, the tricuspid regurgitation pressure gradient was calculated using the simplified Bernoulli equation.

The partial pressure of arterial oxygen was evaluated within 1 day of BPA, brain natriuretic peptide concentrations were evaluated within 1 week of BPA, and the 6-min walking distance and percent diffusing capacity of the lungs for carbon monoxide were evaluated within 1 month of BPA.

### Pre- to post-BPA improvement

We calculated the percentage improvement ([post-BPA−pre-BPA] or [pre-BPA−post-BPA]/pre-BPA×100) in PAP, the CI, PVR, the 6-min walking distance, the tricuspid regurgitation pressure gradient, brain natriuretic peptide concentrations, percent diffusing capacity of the lungs for carbon monoxide, and partial pressure of arterial oxygen.

### Complication of BPA

We investigated the incidence of hemoptysis as a complication during and after BPA by checking the BPA and medical records in our hospital.

### Statistical analysis

Statistical analysis was performed using Prism for Windows, version 8.3.0 (GraphPad Software, San Diego, CA, USA). We used the D’Agostino–Pearson test to assess the normality of the data. Non-normally distributed variables are presented as the median (range), and quantitative results are expressed as the mean ± standard deviation or median (range), as appropriate. The ranges provided in the tables represent the minimum–maximum values. The inter-observer agreement for bronchial artery dilation and perfusion defect segments on SPECT and lung PBV was evaluated using Cohen’s kappa coefficient, with κ>0.8 considered excellent agreement.

We compared the BPA-treated segments, patients’ age, and hemodynamic parameters using the paired t-test or the Wilcoxon signed-rank test between the BPA-treated non-systemic circulation segments and including systemic circulation segments groups, depending on the data distribution. Sex, World Health Organization classification, complications, and the complication of hemoptysis were compared between these two groups using the chi-square test. Perfusion defects on lung PBV and perfusion SPECT were also compared between the groups with dilation of the right and left bronchial arteries and the groups without dilation using the chi-square test.

Two-sided p values were used for all tests. Differences with a p value <0.05 were considered statistically significant.

## Results

In total, 58 patients were included, with 11 (19%) men and 47 (81%) women who had a mean age of 67.8±11.4 years. The patients had a World Health Organization functional class of I (n=2), II (n=28), III (n=26), or IV (n=2; Table 1). Regarding complications, eight patients had pulmonary emphysema and five patients had heart failure. All patients were treated with adequate anticoagulation with warfarin or edoxaban for at least 3 months before BPA to stabilize their condition, and continued on anticoagulation therapy thereafter.

**Table 1.** Demographic and clinical characteristics of patients with CTEPH (n=58)

| **Variable** |  |
|---|---|
| Age (years) | 67.8±11.4 |
| Male sex | 11 |
| WHO functional class |  |
| I | 2 |
| II | 28 |
| III | 26 |
| IV | 2 |
| History of cancer<sup>a</sup> | 2 |
| Previously treated with anticoagulation therapy with edoxaban | 40 |
| Previously treated with anticoagulation therapy with warfarin | 18 |
| Number of lobes for all BPA procedures | Right: 51; left: 16 |
| Number of segments per BPA procedure | 6.2±2.3 (3–12) |

Data are expressed as n or mean ± standard deviation (range).
Abbreviations: BPA: balloon pulmonary angioplasty; CTEPH: chronic thromboembolic pulmonary hypertension; WHO: World Health Organization.
<sup>a</sup>One patient had esophageal cancer and one patient had gastric cancer. Two patients had undergone an operation before the diagnosis of CTEPH.

All lung PBV and lung perfusion SPECT images were successfully acquired in all 58 patients (58 sessions) with no technical or contrast errors. The image quality was considered acceptable for evaluation of the bronchial artery and lung parenchyma in all patients and sessions. All lung segments (n=1044) were evaluated in all 58 patients (58 sessions).

The rate of detecting right and left bronchial artery dilation was 79% (46/58) and 43% (25/58), respectively. The rate of detecting segmental perfusion defects using SPECT was not significantly different between the dilated right bronchial artery group and the non-dilated right bronchial artery group or between the dilated left bronchial artery group and non-dilated left bronchial artery group. The concordance rate for segmental perfusion defects between SPECT and lung PBV was significantly lower in the dilated right bronchial artery group than in the non-dilated right bronchial artery group (p=0.0064).

Additionally, this concordance rate was significantly lower in the dilated left bronchial artery group than in the non-dilated left bronchial artery group (p=0.0385) (Table 2). Regarding all lung segments in all patients, the proportions of segmental lung perfusion defects on lung PBV and perfusion SPECT images and the proportions of the systemic circulation segments within the BPA-treated segments are shown in Table 3. Representative images are shown in Figures 2 and 3. Images of the same case after BPA are also shown in Figure 4 and 5.

**Figure 1:**
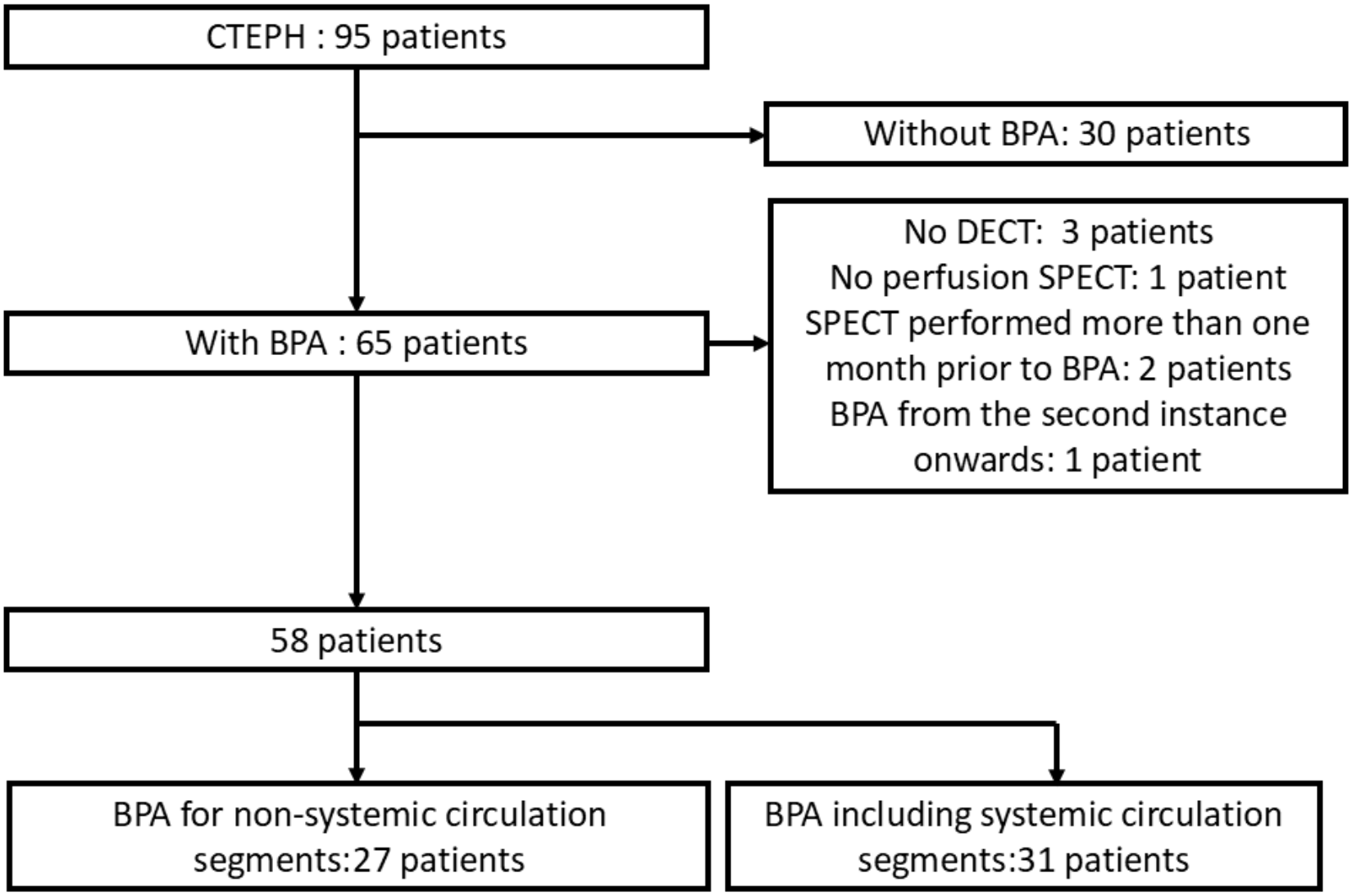
Patient selection flowchart.

**Figure 2:**
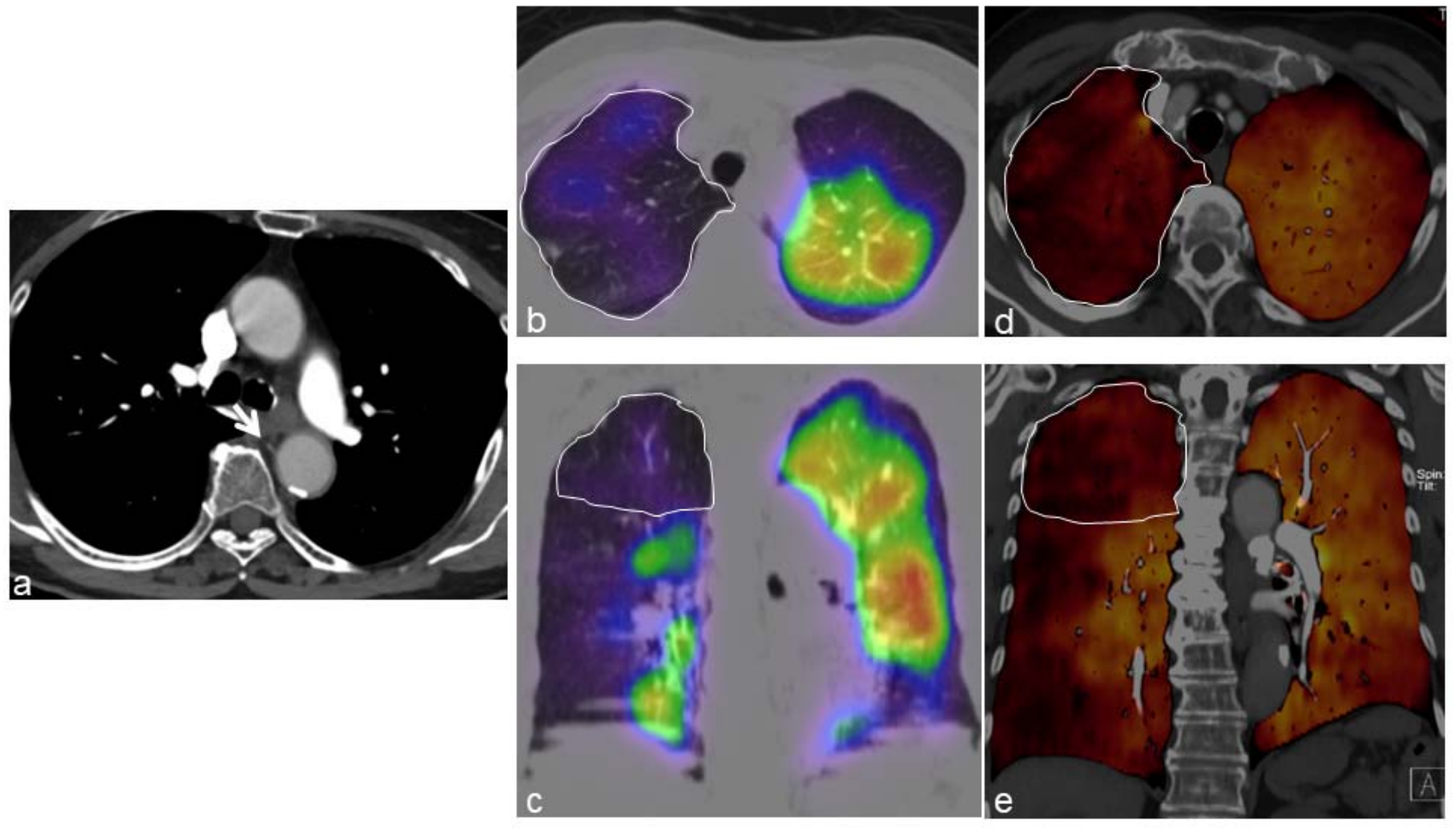
Images of an 81-85-year-old woman diagnosed with chronic pulmonary thromboembolism in the non-systemic circulation group. The patient underwent BPA for right segment 1. (a) Axial CT angiography does not show a dilated right bronchial artery (arrow). (b) Axial SPECT/CT. (c) A coronal SPECT/CT image shows a complete perfusion defect in right segment 1 (region enclosed by the line). (d) Axial lung PBV. (e) A coronal lung PBV image also shows a complete perfusion defect in right segment 1 compared with a perfusion defect area on SPECT/CT (region enclosed by the line). Abbreviations: BPA: balloon pulmonary angioplasty; CT: computed tomography; PBV: perfusion blood volume; SPECT: single-photon emission computed tomography.

**Figure 3:**
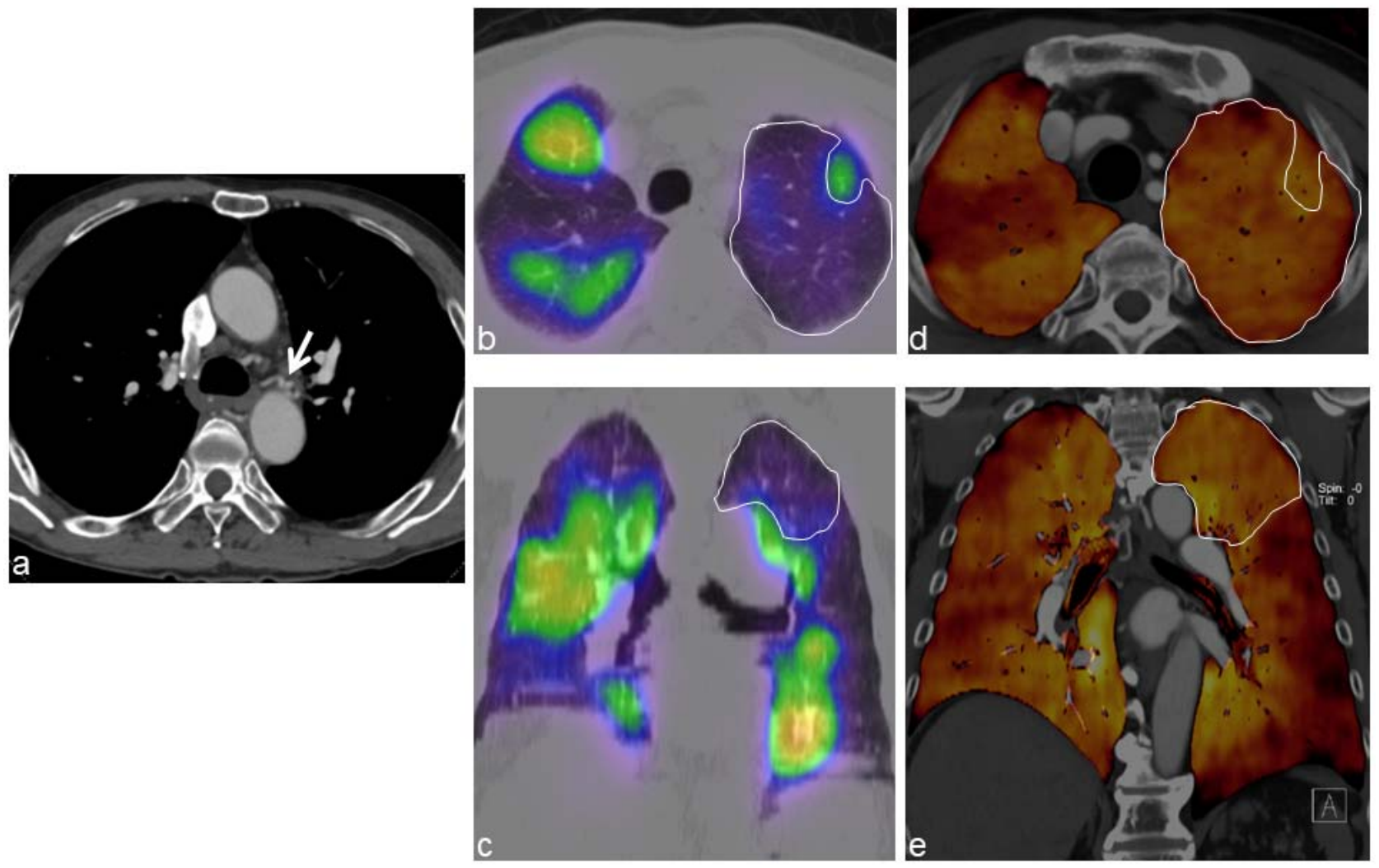
Images of a 76-80-year-old man diagnosed with chronic pulmonary thromboembolism in the systemic circulation group. The patient underwent BPA for left segment 1+2. (a) Axial CT angiography shows a dilated left bronchial artery (arrow). (b) Axial SPECT/CT. (c) A coronal SPECT/CT image shows almost a complete perfusion defect in left segment 1+2 (region enclosed by the line). (d) Axial lung PBV. (e) A coronal lung PBV image does not show a perfusion defect in left segment 1+2 compared with a perfusion defect area on SPECT/CT (region enclosed by the line). Abbreviations: BPA: balloon pulmonary angioplasty; PBV: perfusion blood volume; SPECT: single-photon emission computed tomography.

**Figure 4.**
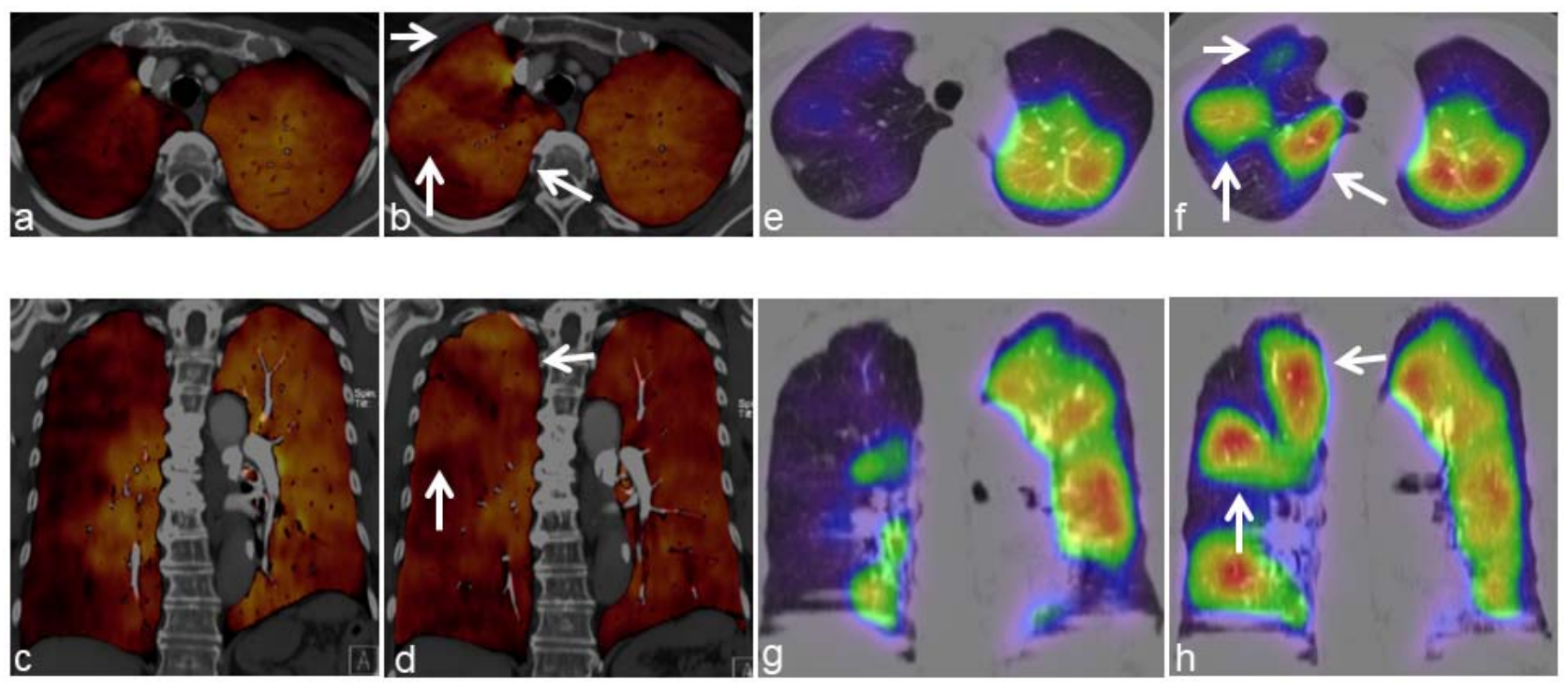
Images of an 81-85-year-old woman diagnosed with chronic pulmonary thromboembolism before and after BPA for right segment 1 (the same case as that in Fig. 2). (a) Axial lung PBV before BPA. (b) Axial lung PBV after BPA. (c) Coronal lung PBV before BPA. (d) Coronal lung PBV before BPA. (e) Axial SPECT/CT before BPA. (f) Axial SPECT/CT before BPA. (g) Coronal SPECT/CT before BPA. (h) Coronal SPECT/CT after BPA. Lung PBV image and SPECT/CT image show a complete perfusion defect in right segment 1 before BPA. After BPA for right segment 1, the lung PBV image and SPECT/CT image show improvement of the right segment 1 perfusion defect (white arrows). Abbreviations: BPA: balloon pulmonary angioplasty; PBV: perfusion blood volume; SPECT: single-photon emission computed tomography.

**Figure 5.**
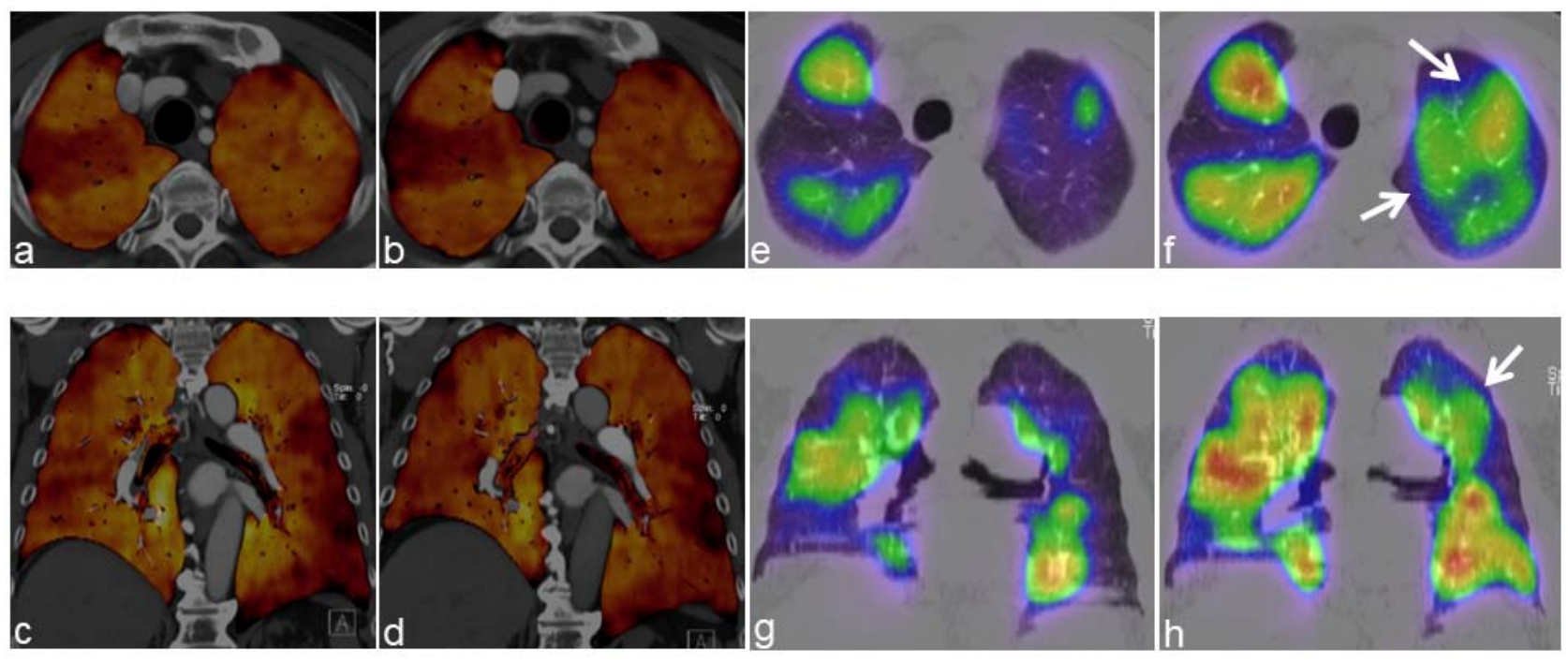
Images of a 76-80-year-old man diagnosed with chronic pulmonary thromboembolism before and after BPA for left segment 1+2 (the same case as that in Fig. 3). (a) Axial lung PBV before BPA. (b) Axial lung PBV after BPA. (c) Coronal lung PBV before BPA. (d) Coronal lung PBV before BPA. (e) Axial SPECT/CT before BPA. (f) Axial SPECT/CT before BPA. (g) Coronal SPECT/CT before BPA. (h) Coronal SPECT/CT after BPA. Lung PBV image does not show a perfusion defect in left segment 1+2 compared before and after BPA. SPECT/CT image show a complete perfusion defect in left segment 1+2 before BPA. After BPA for left segment 1+2, the SPECT/CT image show improvement of the left segment 1+2 perfusion defect (white arrows). Abbreviations: BPA: balloon pulmonary angioplasty; PBV: perfusion blood volume; SPECT: single-photon emission computed tomography.

**Table 2.** Perfusion defect segments on SPECT and SPECT-lung PBV concordance by bronchial artery dilation status (n=58)

| **Variable** | Right bronchial dilation (+) (n=46) | Right bronchial dilation (-) (n=12) | p | Left bronchial dilation (+)<br>(n=25) | Left bronchial dilation (−) (n=33) | p |
|---|---|---|---|---|---|---|
| Perfusion defects on SPECT, n (%) | 342/460 (74.3) | 79/120 (65.8) | 0.0626 | 102/200 (51) | 129/264 (48.9) | 0.7077 |
| Concordance in perfusion defects between SPECT and lung PBV, n (%) | 278/342 (81.3) | 74/79 (93.7) | 0.0064* | 81/102 (79.4) | 116/129 (89.9) | 0.0385* |

\*Significant difference between the two groups.
Abbreviations: PBV: perfusion blood volume; SPECT: single-photon emission computed tomography.

**Table 3.**
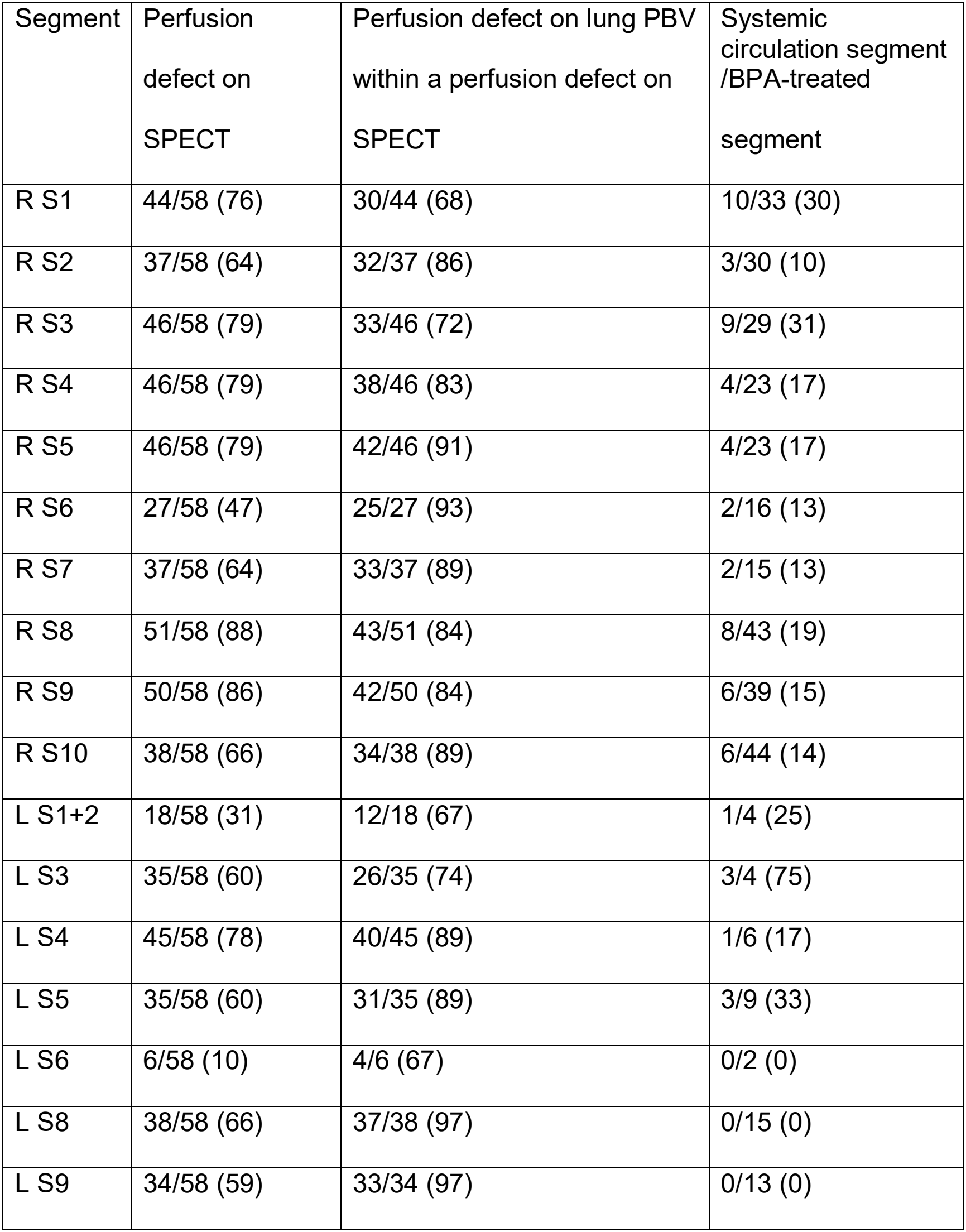
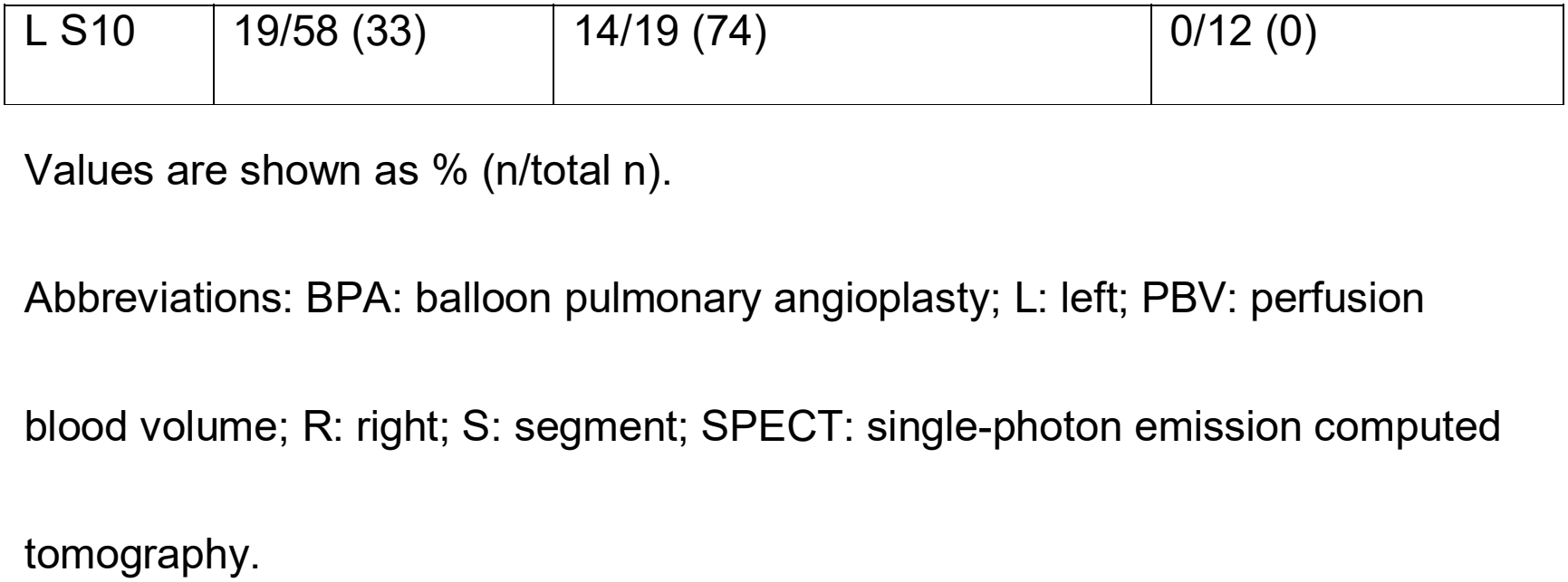
Perfusion defects on SPECT and lung PBV, and systemic circulation segments within BPA-treatment segments (n=58)

Of the 58 patients studied, 27 (47%) had non-systemic circulation segments, and 31 (53%) had systemic circulation segments. There was no significant difference in the number of the BPA-treated segments, age, sex, or World Health Organization classification between the non-systemic circulation and the systemic circulation groups. In the systemic circulation group, the mean number of BPA-treated segments was 6.4±2.1, and the mean number of systemic circulation segments was 2.0±1.0 (Table 4).

**Table 4.** Clinical characteristics, hemodynamics, and complications in non-systemic and systemic circulation groups (n=58)

| **Variable** | **Non-systemic circulation group<br>(n=27)** | **Systemic circulation group<br>(n=31)** | **p** |
|---|---|---|---|
| Number of BPA-treated segments (systemic circulation segments) | 6.0±2.5 | 6.4±2.1 (2.0±1.0) | 0.5373 |
| Age, (years) | 65.5±13.0 | 69.7±9.3 | 0.1638 |
| Male sex | 6 (22) | 5 (16) | 0.7389 |
| WHO functional class |  |  |  |
| I | 1 | 1 | 0.113 |
| II | 9 | 19 |  |
| III | 16 | 10 |  |
| IV | 1 | 1 |  |
| Pulmonary emphysema | 3 (11) | 5 (16) | 0.7119 |
| Heart failure | 3 (11) | 2 (6) | 0.6557 |
| PAP before BPA, mmHg | 40.7±8.5 | 37.6±9.3 | 0.2063 |
| PAP after BPA, mmHg | 30.1±7.8 | 28.4±8.0 | 0.4163 |
| Improvement rate of PAP, % | 25.1±15.6 | 23.3±15.4 | 0.6587 |
| CI before BPA, L/min/m<sup>2</sup> | 2.4±0.5 | 2.8±0.6 | 0.0394* |
| CI after BPA, L/min/m<sup>2</sup> | 3.1±1.0 | 3.2±0.8 | 0.7166 |
| Improvement rate of CI, % | 27.0±31.0 | 19.2±34.1 | 0.3783 |
| CO before BPA, L/min | 3.8±0.8 | 4.1±1.1 | 0.2298 |
| CO after BPA, L/min | 4.6±0.9 | 4.7±1.2 | 0.8032 |
| Improvement rate of CO, % | 26.3±30.8 | 19.6±34.7 | 0.4446 |
| PVR before BPA, dyne/s/cm<sup>−5</sup> | 745.1±242.5 | 620.1±238.2 | 0.0569 |
| PVR after BPA, dyne/s/cm<sup>−5</sup> | 417.9±173.2 | 378.1±150.0 | 0.2909 |
| Improvement rate of PVR, % | 41.7±20.3 | 35.5±24.1 | 0.3099 |
| 6-min walking distance before BPA, m | 363.6±106.8 | 312.8±109.2 | 0.0854 |
| 6-min walking distance after BPA, m | 388.7±112.3 | 353.6±116.6 | 0.2579 |
| Improvement rate of 6-min walking distance, % | 8.7±16.7 | 14.9±20.9 | 0.2238 |
| TRPG before BPA, mmHg | 65.5±13.6 | 60.2±18.5 | 0.2343 |
| TRPG after BPA, mmHg | 52.6±14.9 | 45.8±15.5 | 0.1002 |
| Improvement rate of TRPG, % | 19.2±19.1 | 22.7±18.6 | 0.4915 |
| BNP before BPA, pg/mL | 914.5±1155.2 | 854.3±1496.3 | 0.8682 |
| BNP after BPA, pg/mL | 377.6±568.4 | 324.7±516.2 | 0.7167 |
| Improvement rate of BNP, % | 35.3±42.5 | 31.5±41.7 | 0.7349 |
| %DLCO before BPA, % | 71.9±16.1 | 75.0±14.9 | 0.4494 |
| %DLCO after BPA, % | 74.3±15.1 | 76.5±15.0 | 0.5822 |
| Improvement rate of %DLCO, % | 4.3±11.1 | 3.1±12.6 | 0.6868 |
| PaO<sub>2</sub> before BPA, mmHg | 66.7±10.3 | 66.4±11.0 | 0.9254 |
| PaO<sub>2</sub> after BPA, mmHg | 71.7±10.4 | 69.4±9.5 | 0.3852 |
| Improvement rate of PaO<sub>2</sub>, % | 9.6±21.2 | 6.1±15.2 | 0.4810 |
| Complication of hemoptysis | 6 (22) | 7 (23) | 0.9740 |

Data expressed as n (%) or mean ± standard deviation. \*Significant difference between the two groups.
Abbreviations: BNP: brain natriuretic peptide; BPA: balloon pulmonary angioplasty; CI: cardiac index; CO: cardiac output; DLCO: diffusing capacity of the lungs for carbon monoxide; PaO<sub>2</sub>: partial pressure of arterial oxygen; PAP: pulmonary arterial pressure; PVR: pulmonary vascular resistance; TRPG: tricuspid regurgitation pressure gradient; WHO: World Health Organization.

### Pre- to post-treatment improvement by BPA

There was a significant difference in the CI before BPA between the systemic circulation and non-systemic circulation groups (p=0.0394). However, there was no significant difference in the CI after BPA or in the improvement rate of the CI between the two groups. Similarly, there were no significant differences before or after BPA or in the improvement rate of PAP, CO, PVR, 6-min walking distance, tricuspid regurgitation pressure gradient, brain natriuretic peptide concentrations, percent diffusing capacity of the lungs for carbon monoxide, or partial pressure of arterial oxygen between the two groups (Table 4).

### Incidence rate of hemoptysis

There was no significant difference in the complication of hemoptysis between the non-systemic circulation and systemic circulation groups (Table 4). Moreover, all patients with hemoptysis had mild symptoms and improved spontaneously soon after the intravenous administration of Tranexamic Acid 250mg. Of the 13 patients with hemoptysis, 7 (54%) had the incidence of hemoptysis during BPA. In all of these cases, mild bleeding from the dilated pulmonary artery was observed via pulmonary angiography.

### Analysis of the difference between small number and large number of systemic circulation segments per patient groups

We also examined how the number of systemic circulation segments per patient influences the therapeutic efficacy of BPA. Patients were divided into a “small number” group (1 or fewer systemic circulation segments) and a “large number” group (2 or more systemic circulation segments). Of the 58 patients studied, 31 (53%) had small number systemic circulation segments, and 27 (47%) had large number systemic circulation segments. There was no significant difference in the number of the BPA-treated segments, age, sex, or World Health Organization classification between the small number and large number groups (Table 5).

**Table 5.**
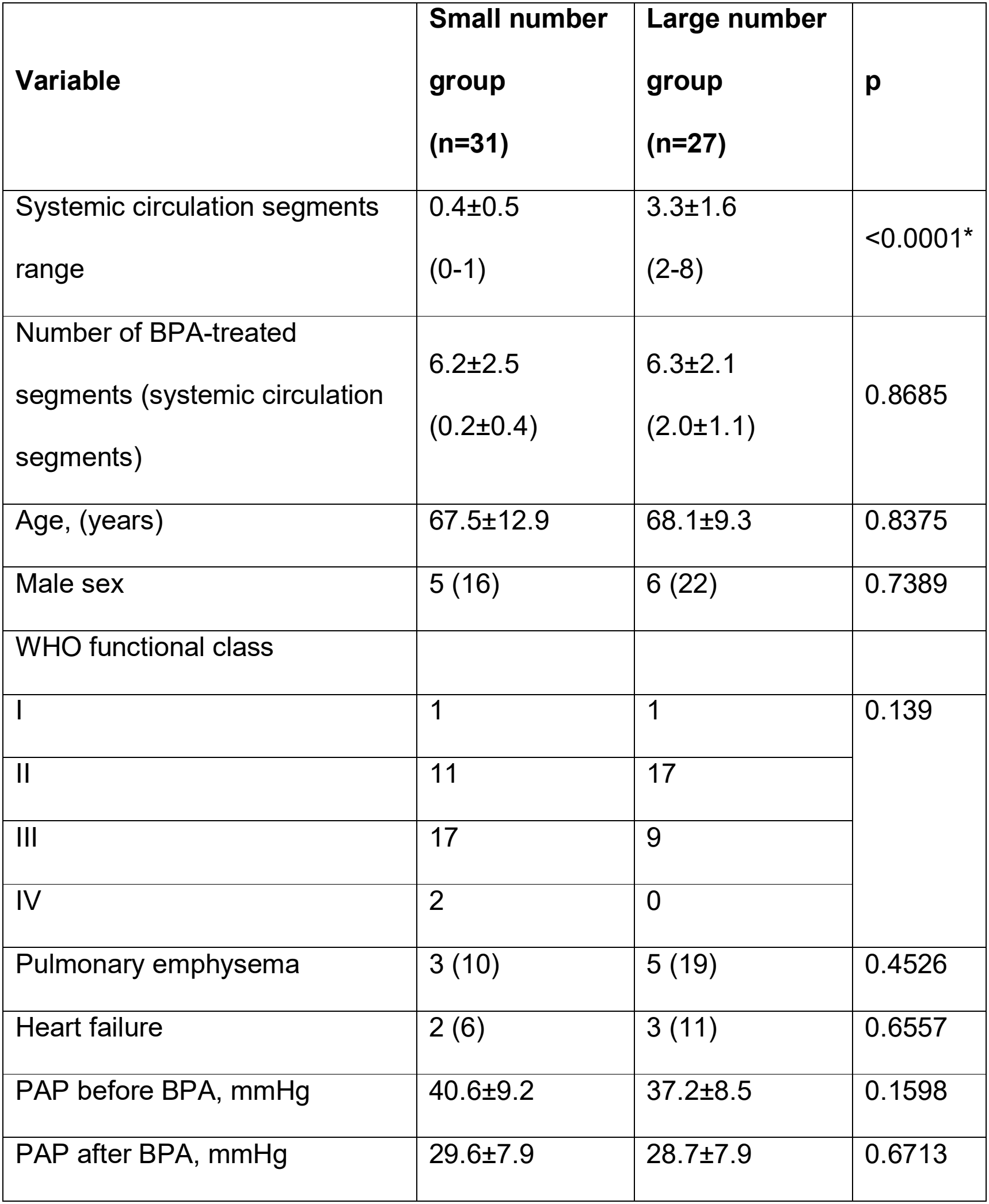
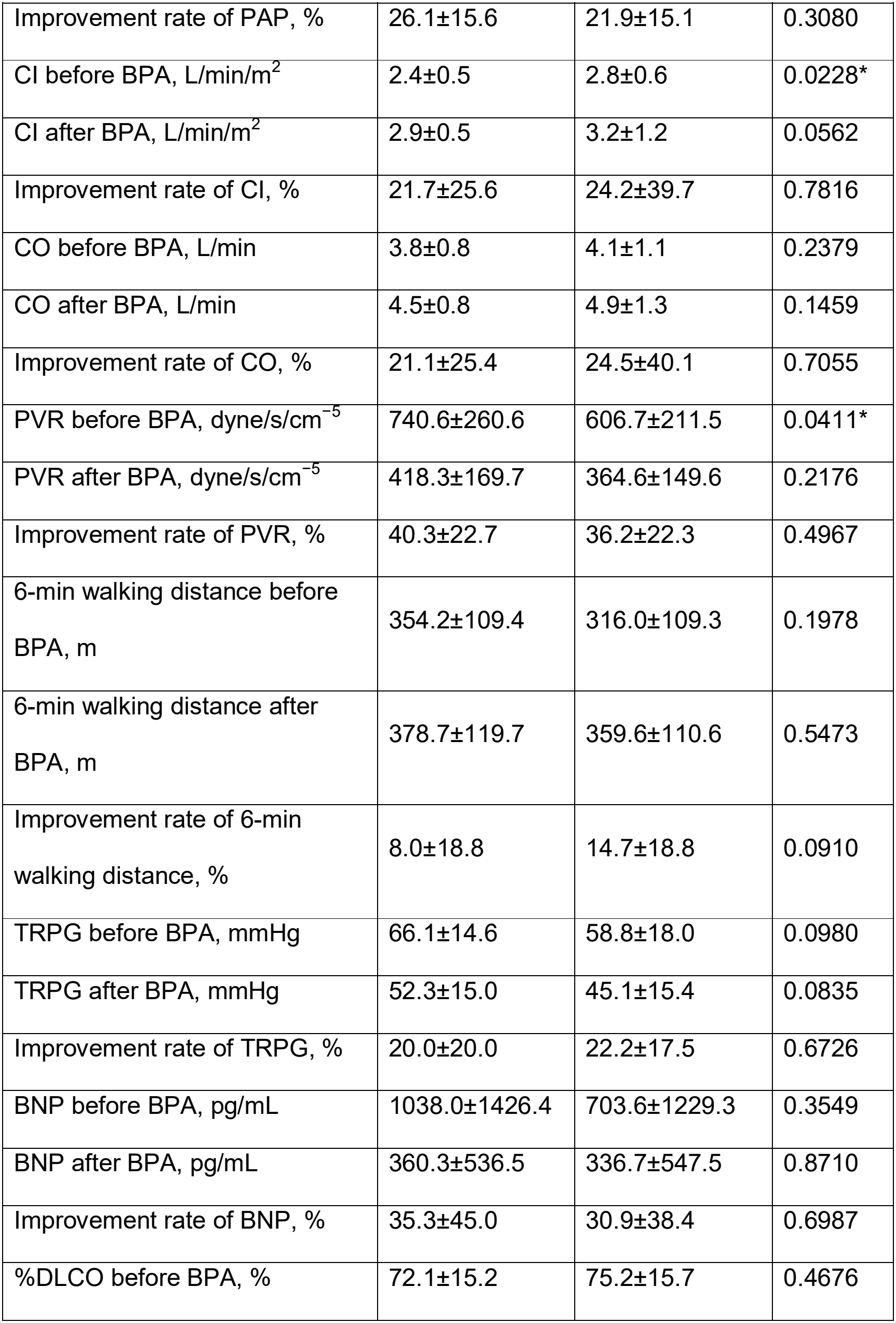
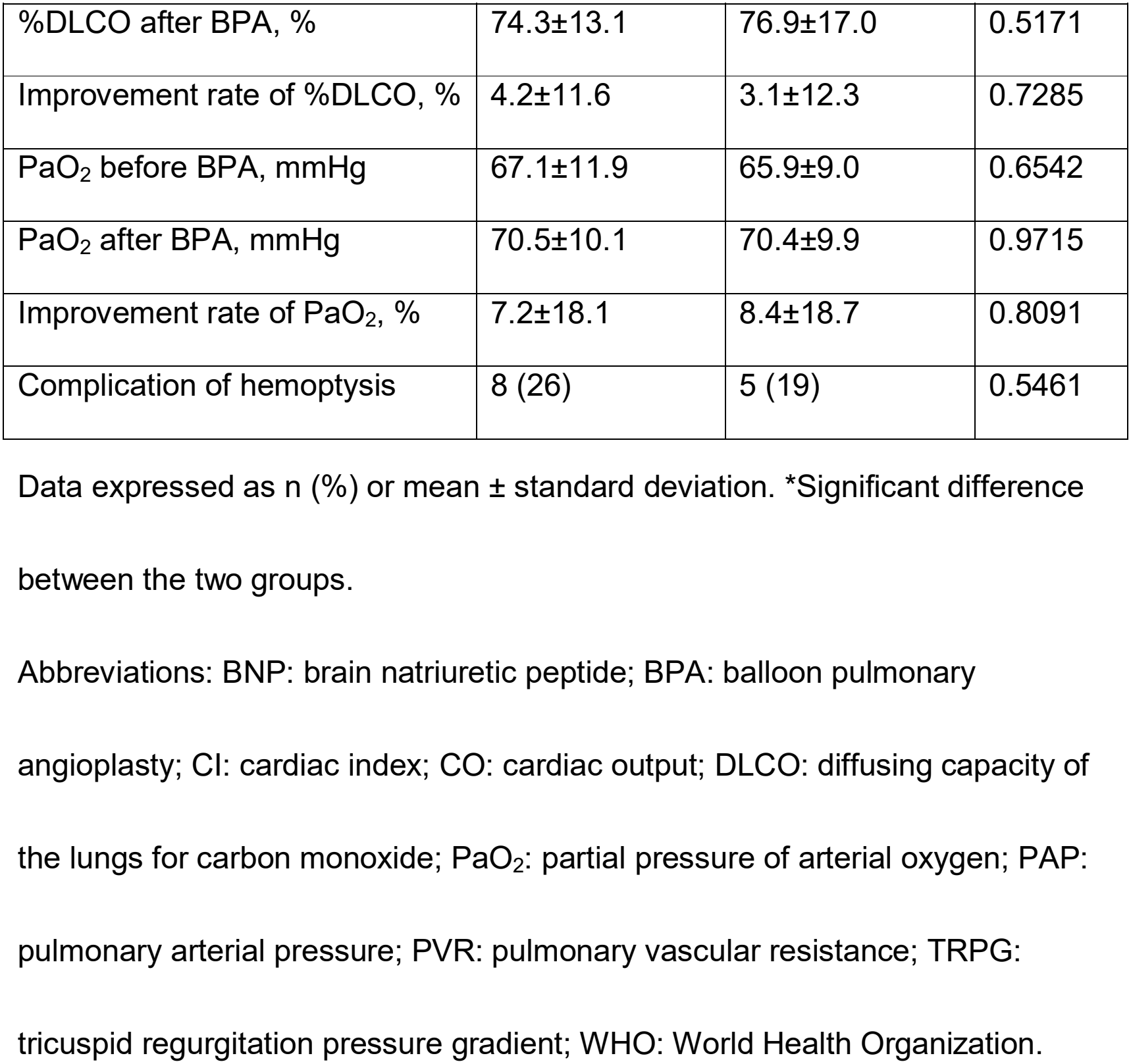
Clinical characteristics, hemodynamics, and complications in small number and large number of systemic circulation segments per patient groups (n=58)

There was a significant difference in the CI and PVR before BPA between the small number and large number groups (p=0.0228 and 0.0411). However, there was no significant difference in the CI and PVR after BPA or in the improvement rate of the CI and PVR between the two groups. Similarly, there were no significant differences before or after BPA or in the improvement rate of PAP, CO, 6-min walking distance, tricuspid regurgitation pressure gradient, brain natriuretic peptide concentrations, percent diffusing capacity of the lungs for carbon monoxide, or partial pressure of arterial oxygen between the two groups. There was also no significant difference in the complication of hemoptysis between the small number and large number groups (Table 5).

### Inter-observer agreement

Inter-observer agreement for bronchial artery dilation was excellent (κ=0.855). Inter-observer agreement for perfusion defect segments on SPECT and lung PBV was also excellent (κ=0.898 and κ=0.804, respectively).

## Discussion

In this study, there was no difference in the effect of treatment by BPA between the non-systemic circulation and systemic circulation groups. There was also no difference in the effect of treatment by BPA between the small number systemic circulation segments and large number systemic circulation segments groups. The similarity between the two results was likely due to a significant overlap between the two groups. The lung is supplied by two distinct vascular systems of the pulmonary and bronchial arteries. The main function of the PA is gas exchange, whereas the bronchial artery provides nutrition to the lung parenchyma, bronchial structures, pulmonary vessels, lymph nodes, and pleura.^22^ Pre-existing anastomoses between the bronchial and PAs might be opened by an abnormal pressure gradient resulting from a decrease in PAP distal to an obstructing lesion in patients with CTEPH. As a result, bronchial artery dilation appears, and this might reflect systemic collateral circulation.^7, 8^

CTEPH is a life-threatening complication with a poor prognosis and is characterized by obstruction of PAs by acute and recurrent PTE.^23^ These changes lead to progressively elevated PAP and PVR and, consequently, right-sided heart failure.^24^ BPA is a promising treatment and greatly improves PAP, PVR, the rate of right-sided heart failure, and exercise capacity, all of which are important indicators of the clinical status of selected patients with inoperable CTEPH.^25–31^ Therefore, because the therapeutic effect of BPA is primarily achieved by relieving PA stenosis due to PTE and reducing right heart load, blood flow in the systemic circulation may play only a minor role. On the other hand, both CI and PVR tended to be significantly better in the systemic circulation group before BPA, and increase in blood flow from the systemic circulation may have contributed to the improvement in CI and PVR in patients with CTEPH. However, the differences were erased after BPA. Therefore, it may show that the group without systemic circulation benefitted more from BPA. For treatment effect, poor subpleural perfusion in the capillary phase of pulmonary angiography is associated with less developed bronchial arteries owing to the presence of small vessel disease with diffuse distal thrombosis, and it is a predictor of BPA failure.^32^ Although the results indicating that cases with poor bronchial artery dilation show a poor therapeutic response to BPA differ from the current findings, the reason for this discrepancy may be because that study evaluated only the presence or absence of peripheral bronchial artery development.

A staged BPA procedure with a limited number of dilated PA segments per session is preferred, and the multiple sessions are needed for hemodynamic results.^33^ BPA should be performed starting from the area where the treatment is most effective. We believe that if there was a difference in the therapeutic efficacy of BPA between regions with and without systemic arterial blood flow, the specific sites for the procedure would need to be considered. However, this study showed no such difference between these regions.

Lung PBV images sometimes reflect the iodine distribution from systemic collateral supply in the pulmonary parenchyma because of the dynamics of intravenously injected contrast media.^9–13^ Intravenously injected contrast-enhanced DECT cannot distinguish strictly PA blood flow from systemic collateral supply in the pulmonary parenchyma. This limitation has also been noted in previous literature on pulmonary masses.^34^

We are not able to definitively conclude that the discrepancy segments between lung PBV and perfusion SPECT in this study showed an increased systemic collateral flow area. However, the incidence rate of discrepancy segments was higher in the dilated bronchial artery group than in the non-dilated bronchial artery group, which supports our hypothesis. There was no significant difference in the rate of detecting segmental perfusion defects on SPECT between the dilated right bronchial artery group and the non-dilated right bronchial artery group. However, this difference was close to statistical significance. The dilated bronchial artery group showed a greater number of perfusion defect areas than the non-dilated bronchial artery group, which may reflect severe CTEPH. There was no significant difference in the incidence of hemoptysis between the non-systemic circulation and systemic circulation groups.

## Limitations

This study has some limitations. First, we included patients from a single institution. Therefore, this study lacked an external validation cohort. Second, BPA-treated segments in the systemic circulation group had no systemic circulation segments and systemic circulation segments. The systemic circulation segments represented approximately one third of the total treated segments. However, treating only the segments with systemic circulation, or only those without it, in a single session for all patients appears to be difficult. Third, intravenously injected contrast-enhanced DECT cannot depict only the bronchial artery and systemic collateral supplies to the lung parenchyma. Intra-aortic injection of contrast media prevents contamination of enhancement from the right heart system including PA and can be used to detect and estimate bronchial pulmonary shunt flow.^7, 35^ This technique may evaluate only the bronchial artery and systemic collateral supplies to lung parenchyma. However, performing this invasive test in all patients with CTEPH is difficult.

Finally, lung PBV may visually reflect parenchymal arterial perfusion, including the PA and systemic circulation. In this study, pulmonary perfusion was not actually quantified.

## Conclusions

This study showed no difference in treatment efficacy in patients with CTEPH between those in whom BPA was performed in the systemic circulation region and those in whom BPA was not performed in this region. There was no significant difference in the complication of hemoptysis between these two groups. Our findings suggest that, regarding the therapeutic efficacy and safety of BPA, the clinical primary goal should be to alleviate pulmonary artery stenosis caused by PTE, rather than focusing on the systemic circulation.

## Data Availability

The data underlying this article will be shared on reasonable request to the corresponding author.

## Nonstandard Abbreviations and Acronyms

BPA: balloon pulmonary angioplasty
CI: cardiac index
CT: computed tomography
CTEPH: chronic thromboembolic pulmonary hypertension
CO: cardiac output
DECT: dual-energy CT
PA: pulmonary artery
PAP: pulmonary arterial pressure
PBV: perfusion blood volume
PH: pulmonary hypertension
PTE: pulmonary thromboembolism
PVR: pulmonary vascular resistance
SPECT: single-photon emission computed tomography

## Acknowledgments

We thank Ellen Knapp, PhD, from Edanz (https://jp.edanz.com/ac) for editing a draft of this manuscript.

## Sources of Funding

None.

## Disclosures

All authors report no conflicts.

## Notes

### Competing Interest Statement

The authors have declared no competing interest.

### Author Declarations

This study was approved by the Institutional Review Board of the Nagasaki University Hospital (The date of approval (16/9/2020) and the project identification code (20091416)). Our institutional review board approved this study and written informed consent was waived by the institutional review board because the study was retrospective.

